# PM_2.5_ and PM_10_ in Dakar, Senegal: temporal trends, forecasting, local emission influences and avoidable long-term mortality

**DOI:** 10.64898/2026.12.21.26371107

**Authors:** Mouhamadou Lamine Daffe, Ousmane Diouf, Letisha Najjemba, Dorothy Mailosi, Ngu Winston Asanga, Fankoua Tchaptchet Luc Baudoin, Suzan Nakasendwa, Christine Ger, André Dioh, Aminata Mbow-Diokhane, Anicet Onana Akoa, Miranda Barasa, Fatoumata Bah, Bertrand Hugo Mbatchou, Jay Grenfield, Sophie Dabo-Niang, Agnes Kiraga, Moussa Sarr, au nom du consortium Data Science Without Borders

## Abstract

**Background:** Particulate matter (PM_2.5_ and PM_10_) is associated with increased mortality, but in Senegal health risk assessment is limited by scarce air quality monitoring. This study proposed an alternative approach to characterize the temporal evolution of PM_2.5_ and PM_10_ in Dakar, forecast their concentrations, assess local emission influences and estimate long-term avoidable mortality.

**Methods:** We used PM data collected from 2010 to 2020 by the Senegalese Air Quality Monitoring Center, with missing values imputed using SARIMA. SARIMA, Prophet and XGBoost models were compared using RMSE and MAE, and the best model was used to forecast concentrations to 2030. A Prophet model with station type as a covariate compared urban background, industrial and traffic sites. Avoidable mortality was estimated using attributable fractions, assuming projected 2021 - 2030 exposure was reduced to Senegalese or WHO guideline values.

**Results:** PM concentrations frequently exceeded guideline values and peaked from December to February. PM_10_ levels were highest at the urban background station and 15% to 27% lower at industrial and traffic stations, while PM_2.5_ did not differ between stations. XGBoost performed best, projecting average annual exposures of 33.3 µg/m^3^ for PM_2.5_ and 134.5 µg/m^3^ for PM_10_. Meeting Senegalese and WHO guideline values could avoid 6.2% and 19.6% of natural-cause mortality for PM_2.5_, and 31.0% and 37.4% for PM_10_.

**Conclusion:** PM levels in Dakar appear to reflect a regional, mainly mineral component on which local emissions are superimposed. Controlling dust resuspension and local combustion sources could reduce this burden, although PM_10_ estimates should be interpreted with caution

## INTRODUCTION

Air pollution refers to its contamination by chemical, physical or biological agents that alter its natural characteristics [1]. This pollution primarily consists of gaseous compounds and Particulate matter (PM) [2,3]. Particulate matter refers to solid and liquid particles suspended into air [2,4]. These particles are classified according to their aerodynamic diameter and composed of organic and inorganic substances adsorbed onto their surfaces, including Polycyclic Aromatic Hydrocarbons (e.g., benzo[a]pyrene (B[a]P), naphthalene, chrysene) and heavy metals (e.g., arsenic, cadmium, nickel, lead) [4–8]. Based on particles size, PM is categorized as coarse (PM_10_) or fine (PM_2.5_) when their diameters are ≤ 10 µg and ≤ 2.5 µm, respectively [6,9]. These particles can be emitted directly into air (primary particles) or formed secondarily through chemical transformation of gaseous precursors (secondary particles) [4]. Natural sources of primary particles mainly include soil erosion, sea spray and volcanic eruptions [10]. Anthropogenic sources include industrial activities, household heating and cooking, waste management, and road traffic [10]. In recent years, energy, transportation and food demands have increased across large sub-Saharan African countries due to rapid urbanization, population growth and economic development [11]. This has led to a rise in vehicle ownership, increased use of solid fuels for cooking and heating, and inadequate waste management practices, which combined with industrial activities and unpaved roads in several localities, have contributed to high emissions of pollutants [12]. This situation is reflected in air quality monitoring data from Dakar (Senegal), which shown that Particulate matter concentrations frequently exceed the World Health Organization and Senegalese guideline specified in *table 1* [13,14].

**Table 1:** Recommended Air Quality Guideline (AQG) levels (µg/m^3^) [14].

| Pollutant | WHO guidelines values |  | Senegal national guidelines values |  |
|  | 24 hours | Annual | 24 hours | Annual |
|---|---|---|---|---|
| PM<sub>2.5</sub> | 15 | 5 | 75 | 25 |
| PM<sub>10</sub> | 45 | 15 | 150 | 40 |

The size and chemical composition of PM are major determinants of their ability to penetrate the respiratory system and of their associated adverse health effects [4,15,16]. Depending on their size, PM may reach distal regions of the respiratory tract, induce local inflammation, promote airway remodeling, and contribute to the development of obstructive respiratory diseases such as Chronic Obstructive Pulmonary Disease (COPD) [17–21]. Particulate matter can also after the function and responses of resident lung cells including epithelial cells and alveolar macrophage, leading to Acute Lower Respiratory Infection (ALRI) such as pneumonia and bronchiolitis [22,23]. Fine Particulate matter (PM_2.5_) has received particular attention due to its small size and ability to bypass respiratory defenses mechanisms, enter the systemic circulation, and cross the blood–brain barrier [24]. This exposure leads to cardiovascular alterations, including increased production of reactive oxygen species, impairing antioxidant defenses, endothelial barrier dysfunction, elevated blood pressure, and enhanced coagulation and thrombosis [24,25]. PM_2.5_ exposure can also reduce nitric oxide bioavailability, a key mediator of vasodilation, while increasing the production of endothelin-1, a potent vasoconstrictor [24]. These alterations disrupts vascular homeostasis and promote plaque formation, arterial stiffening, which increase susceptibility to ischemic events such as Stroke and Ischemic Heart Diseases (IHD) [24]. Through these biological mechanisms, PM contributes to the development of both respiratory diseases, such as COPD and ALRI and cardiovascular diseases, including Stroke and IHD. This evidence has motivated numerous epidemiological studies investigating associations between PM exposure and hospital admission for these conditions, as well as mortality rates [26–34]. The resulting exposure-response relationships, expressed as Relative Risks (RRs), constitute the basis of routine Air pollution Health Risque Assessment (AP-HRA) worldwide. However, in Senegal, the implementation of AP-HRA is hampered by inadequate health outcome management systems and limited air quality monitoring. Air quality monitoring relies on a network of stations installed in Dakar, most of which are currently out of service. This situation leads to significant gaps in population exposure assessment, a critical step in AP-HRA. In light of these limitations, there is a clear need for alternative approaches capable of overcoming these constraints. Therefore, the present study aims to propose an alternative approach and to generate robust scientific evidence to support exposure-reduction policies. Specifically, this aims to: (i) characterize temporal evolution of Particulate matter (PM_2.5_ and PM_10_) concentration in Dakar; (ii) develop statistical models to forecast daily mean concentrations and to compare PM levels across monitoring station types, each representing a predominant local emission influence; (iii) estimate annual avoidable long-term mortality by calculating Attributable Fractions (AFs) using RR derived from meta-analyses.

## METHODS

### Setting and study design

This is a retrospective longitudinal study conducted in Dakar (*cf*., *figure 1*), a 550 km^2^ peninsula located in the far west of Senegal, representing 0.3% of the national territory [35]. Dakar concentrates 23% of the country’s population, representing a density of 5,374 inhabitants/km^2^ [36]. Rapid urbanization in Dakar has led to environmental degradation, increasing population vulnerability environmental stressors [36]. Economically, Dakar accounts 55% of the national GDP and hosts 80% of businesses [37], suggesting higher pollution levels compared to other regions of country. Furthermore, Dakar contains more than half of the national vehicle fleet, predominantly composed of outdated vehicles that emit large volumes of pollutants into air. In addition, many households rely on biomass burned in open fires or inefficient stoves, generating substantial pollutant emissions [38].

**Figure 1:**
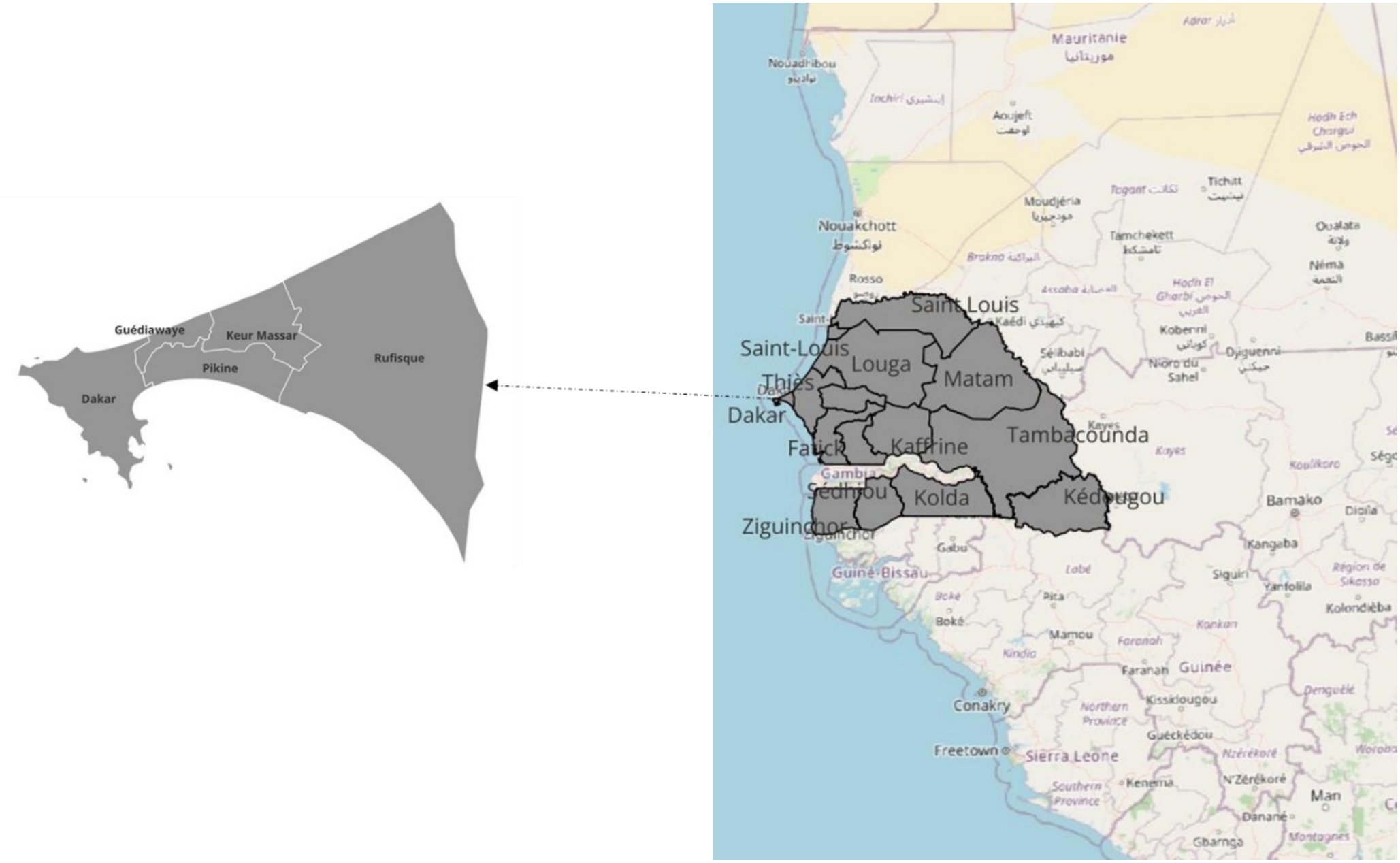
Map of Dakar

Air quality in Dakar is monitored through a surveillance network managed by the national Air Quality Monitoring Center (CGQA). This network consists of references stations strategically located at different sites to capture the contribution of major emission sources to pollution levels [38–40] (*cf*., *table 2*).

**Table 2:** Description of Particulate matter monitoring through CGQA and expected predominant influence.

| Location | Particulate matter |  | Type of station | Predominant emission influence |
|  | PM<sub>2.5</sub> | PM<sub>10</sub> |  |  |
|---|---|---|---|---|
| Boulevard de la République | x | x | Urban traffic | Road traffic (city-center commercial area) |
| Medina |  | x | Urban traffic | Road traffic and residential emissions |
| HLM |  | x | Urban background | Urban background (city-wide levels) |
| Bel Air | x | x | Urban industrial | Industrial activities and power plant |
| Yoff |  | x | Regional Background | Background pollution and Saharan dust |

### Data sources and preprocessing

Data were obtained as daily averages (from January 1, 2010 to December 31, 2020) from CGQA. These data were aggregated to create a single dataset for each pollutant and specific monitoring station. Each dataset was explored to understand distributions, identify and impute missing values. Various techniques were tested for imputation, including the mean, median, K-nearest neighbor, Kalman filter, linear interpolation and Seasonal Autoregressive Integrated Moving Average (SARIMA). The distributions before and after imputation were compared using Wilcoxon test. This comparison allowed the validation of SARIMA method as imputation technique. For each pollutant, a single dataset was created by aggregating resulting specific station.

### Statistical Analysis and Health Risk Assessment

For each pollutant, daily mean concentrations were derived by computing the arithmetic mean concentration of measurements collected across all monitoring stations. The resulting aggregated time series was plotted to characterize the temporal evolution of pollutant concentrations and to compare observed levels with Senegalese and WHO guideline values. These time series were subsequently used to develop several predictive models, including Prophet, SARIMA (Seasonal Autoregressive Integrated Moving Average) and XGBoost (eXtreme Gradient Boosting), to forecast daily mean concentrations up to December 31, 2030. The performance of these models was compared using the Root Mean Square Error (RMSE) and the Mean Absolute Error (MAE). Predictions from the best-performing model were aggregated into annual mean concentrations for each forecast year (2021 - 2030), and these annual means were then averaged to obtain the projected average annual exposure to PM_2.5_ and PM_10_, which served as the exposure level in the health impact assessment. In addition, station-type effects were estimated using Prophet models fitted to a long-format dataset (one observation per station and per day), with station type included as an additional regressor coded as indicator variables. The urban background station (HLM) was used as the reference for PM_10_, and the industrial station (Bel Air) for PM_2.5_, which was measured at only two stations. As each station was sited to represent a predominant emission influence [40], differences between stations were interpreted as indicators of the relative importance of these influences. For each pollutant, additive and multiplicative specifications were compared using cross-validated RMSE, and the multiplicative model was retained for both pollutants. In this model, *100 × β* represents the percentage difference in concentration relative to the reference station. Uncertainty was assessed using a moving-block bootstrap. Two hundred bootstrap replicates were generated by resampling consecutive blocks of 30 days, retaining all station observations for each selected date to preserve contemporaneous dependence across stations and maintaining the temporal order within blocks. The selected model was refitted to each replicate, and 95% confidence intervals were derived from the 2.5th and 97.5th percentiles of the bootstrap distribution of each coefficient. Pairwise differences between stations were tested using bootstrap tests, in which the estimated difference was divided by its bootstrap standard error and compared with the re-centred bootstrap distribution. For PM_10_, p-values for the six pairwise comparisons were adjusted using the Westfall–Young step-down maxT procedure to control the family-wise error rate; for PM_2.5_, a single comparison was performed. Statistical significance was set at the 5% level using the adjusted p-values. The proportion of deaths from natural causes, respiratory and circulatory diseases that could be avoided in the long term was estimated under scenarios in which exposure levels were reduced to the WHO and Senegalese national guideline values. All analyses were performed using the R statistical computing environment. The approach is based on the calculation of the Attributable Fraction (AF) using the following formulas:

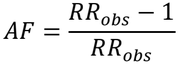

where:

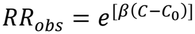

and:

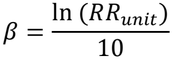

with:

*RR*_*Obs*_: *Relative Risk for Observed Concentration; RR*_*unit*_: *Relative Risk associated with a 10* µg/m^3^ in pollutant concentration, *β: Slope of Exposure-Risk function; C: annual mean exposure; C*_*0*_: *WHO or Senegal national guideline values*).

The RR_unit_ used in this study are derived from recent meta-analyses [41] and corresponds to the risk associated with a 10 µg/m^3^ increase in level of each pollutant (*cf. Table 3*). *Attributable fractions were interpreted as the proportion of deaths that could theoretically be avoided in the long term if exposure were sustainably reduced to each counterfactual level. This interpretation assumes a causal and log-linear concentration–response relationship. Uncertainty was quantified by applying the lower and upper 95% confidence limits of each RR. Because PM*_*2*.*5*_ *is a fraction of PM*_*10*_, *AFs for the two pollutants were not summed*.

**Table 3:** Relative Risk of mortality per 10 μg/m^3^ increase in long-term exposure to ambient PM_2.5_ and PM_10_.

| Mortality | PM<sub>10</sub> |  | PM<sub>2.5</sub> |  |
|  | RR | 95% CI | RR | 95% CI |
|---|---|---|---|---|
| Natural causes (all cause of mortality except accidents, suicide and homicide) | 1.04 | [1,03 – 1.06] | 1.08 | [1,06 – 1.09] |
| Respiratory causes (COPD, ALRI) | 1.12 | [1.06 – 1.19] | 1.10 | [1.03 – 1.18] |
| Cardiovascular causes (IHD, Stroke) | - | - | 1.11 | [1.09 – 1.14] |

## RESULTS

### Data description

As illustrated in *table 4*, the exploration of datasets from the different monitoring stations reveals heterogeneous levels of missing data. Regarding PM_2.5_, the missing data account for 35.1% and 23.9% for Bel Air and Boulevard de la Republique respectively while for PM_10_, the proportions are estimated at 37.9 (Bel Air), 31.7 (Boulevard de la Republique), 44,4% (Medina) and 39.9% (HLM). These gaps were addressed through SARIMA-based imputation, which provided a complete and continuous time series.

**Table 4:** Overview of missing values (%) across monitoring station.

| Monitoring station | Particulate matter |  |
|  | PM<sub>2.5</sub> | PM<sub>10</sub> |
|---|---|---|
| Boulevard de la République | 35.1 | 31.7 |
| Medina | - | 44.4 |
| HLM | - | 39.9 |
| Bel Air | 23.9 | 37.9 |

### Temporal evolution of Particulate matter in Dakar

Similar variations are observed in daily mean concentration of PM_10_ and PM_2.5_, characterized by a seasonal component (*cf. figure 2*). Peak concentrations consistently occur during the December-January-February quarter, while the lowest concentrations are recorded between July and September. In addition, concentrations are almost above WHO and Senegalese guideline values. The averages daily mean concentrations are estimated at 36.16 μg/m^3^ and 147.98 μg/m^3^ for PM_2.5_, and PM_10_, respectively.

**Figure 2:**
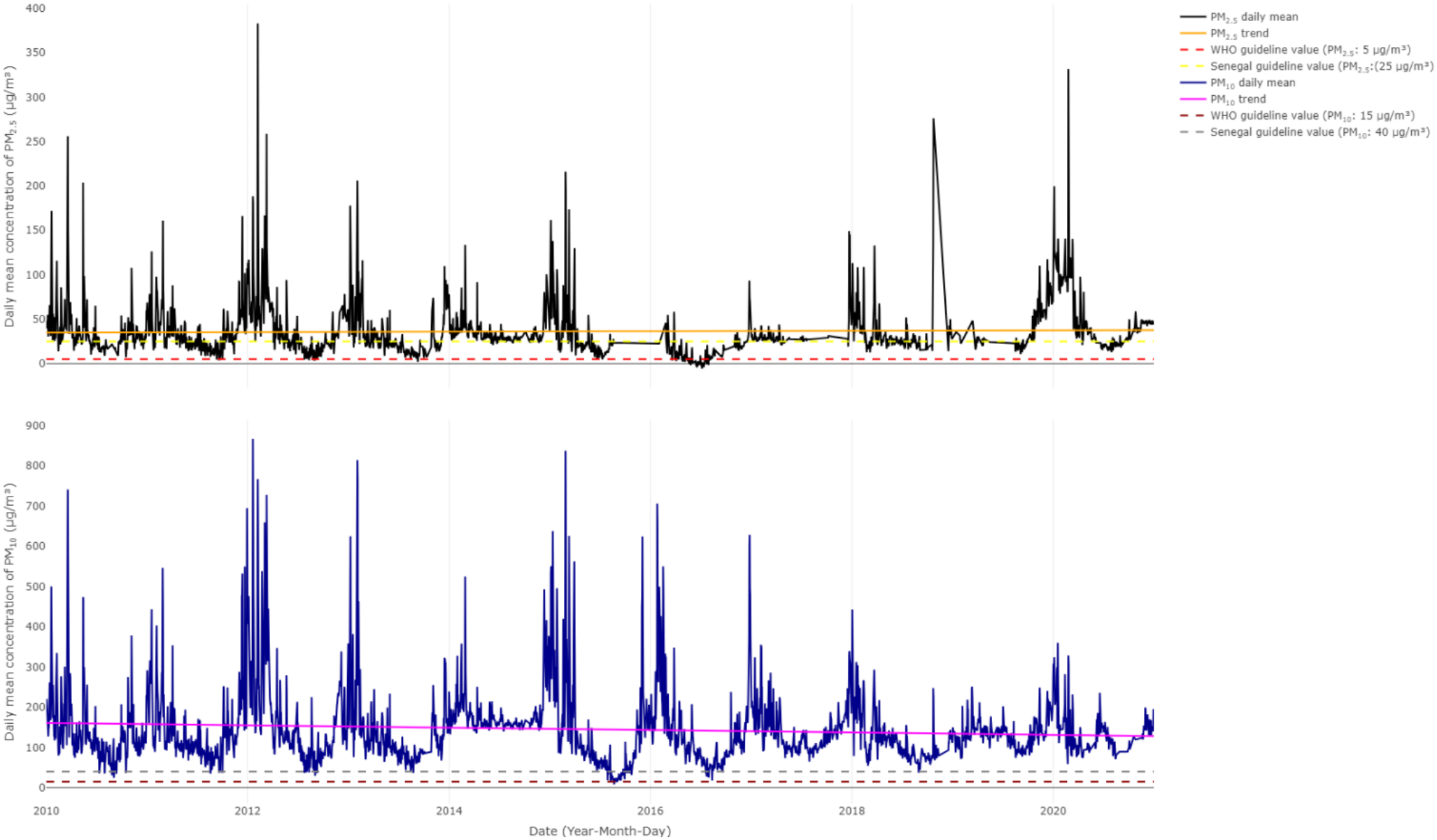
Variation of daily mean concentration of PM_10_ and PM_2.4_ from 2010 to 2020 in Dakar

### Modelling and forecasting of daily mean concentrations

For both PM_2.5_ and PM_10_, a good agreement is observed between the developed models and the observed data over the 2010 – 2020 period. However, forecasts generated using the PROPHET and SARIMA models are associated with increasing uncertainty over time, whereas predictions obtained from the XGBoost model are lower and remain relatively stable over the years. For PM_2.5_, the evaluation metrics (RMSE and MAE) are estimated at 32.9 and 25.9 for PROPHET, 16.7 and 8.4 for SARIMA, and 6.4 and 4.4 for XGBoost, respectively. Regarding PM_10_, the corresponding values are 116 and 80.4 for PROPHET, 43.1 and 24.4 for SARIMA, and 24.2 and 16.8 for XGBoost. In light of these results, XGBoost appears to be the most robust model for predicting PM2.5 and PM10 concentrations (*cf. figure 3*).

**Figure 3:**
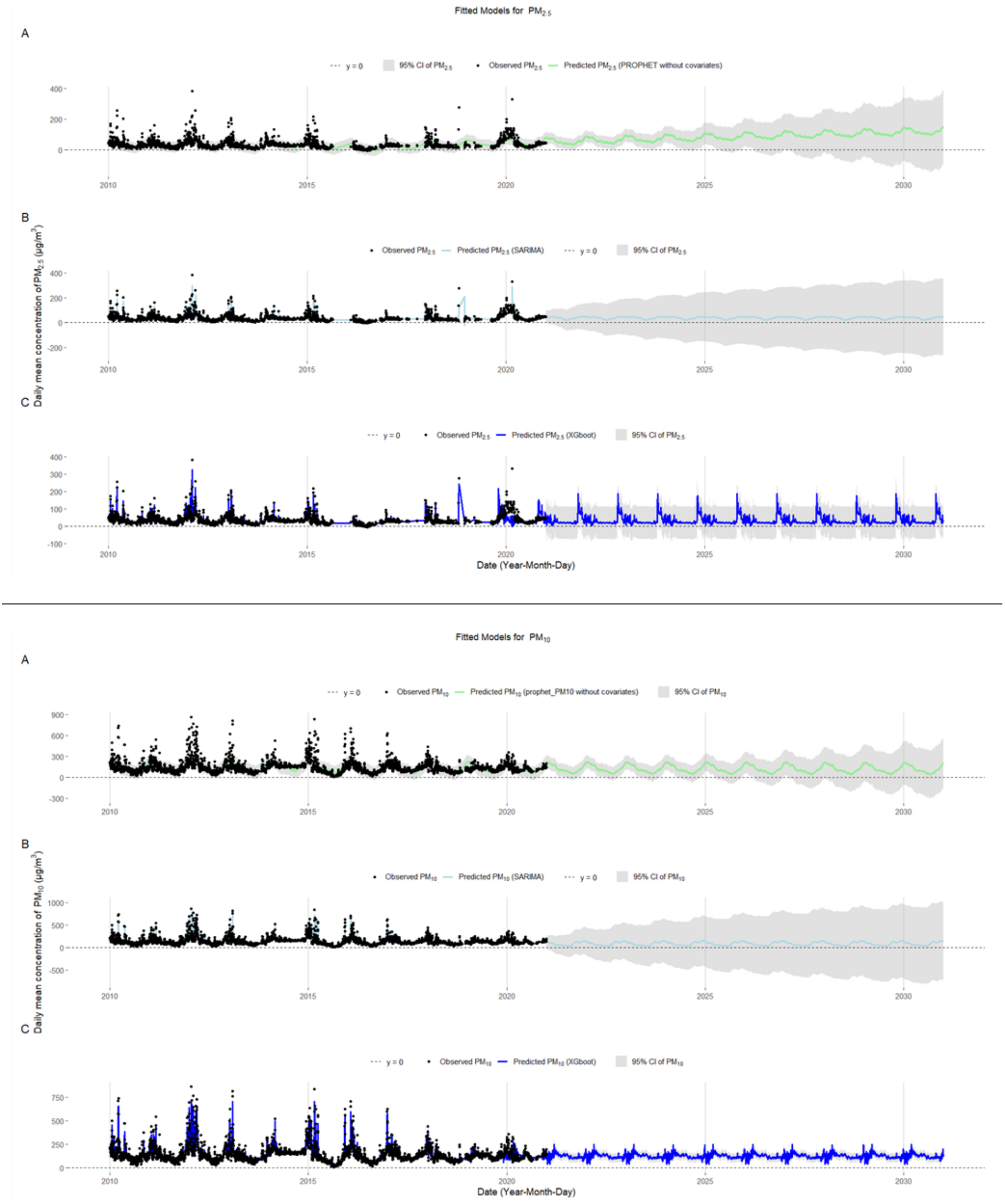
Comparison of fitted models (PROPHET (A), SARIMA (B), XGBoost (C)) for PM_2.5_

### Local emission influences

For PM_10_, the multiplicative Prophet model performed slightly better than the additive model (cross-validated RMSE 119.04 vs 119.34) and was retained. Compared with the urban background station, PM_10_ levels were significantly lower at Bel Air industrial station (% [95%CI]: −14.9% [−19.5 to −9.5]), Boulevard de la République traffic station ((% [95%CI]: −21.3% [−25.7 to −17.5]) and Medina traffic station ((% [95%CI]: −26.6% [−33.1 to −20.2]). Among the other pairwise comparisons, only the Medina traffic station and Bel Air industrial station differed significantly. For PM_2.5_, the multiplicative model also performed slightly better (cross-validated RMSE 33.37 vs 34.26). Mean PM_2.5_ at Boulevard de la République traffic station did not differ from that at Bel Air industrial station. Overall, PM_10_ levels were highest at HLM background station, and no difference in PM_2.5_ was observed between the traffic and industrial stations (*cf. table 6*).

**Table 6:** Differences in mean PM concentrations between monitoring stations (multiplicative Prophet models)

| Type of station | PM<sub>10</sub> |  | PM<sub>2.5</sub> |  | Predominant emission influence |
|  | % [95%CI] | *p<sup>a</sup>* | % [95%CI] | *p<sup>a</sup>* |  |
|---|---|---|---|---|---|
| HLM (Urban background) | Reference | - | - | - | Urban background (city-wide levels) |
| Bel Air (Urban industrial) | -14.9 [-19.5; -9.5] | 0.002 | Reference | - | Industrial activities and power plant |
| Boulevard de la République (Urban traffic) | -21.3 [-25.7; -17.5] | 0.002 | +0.7 [-28.6; 30.0] | 0.955 | Road traffic (city-center commercial area) |
| Medina (Urban traffic) | -26.6 [-33.1; -20.2] | 0.002 | - | - | Road traffic and residential emissions |

*% = 100 × β, difference relative to the reference station; 95% bootstrap confidence intervals.*
*<sup>a</sup>Adjusted for multiple comparisons (Westfall–Young).*

### Exposure levels and avoidable long-term mortality

Predictions from XGBoost were used to estimate annual mean concentrations of 33.26 µg/m^3^ (SD = 5.67) for PM_2.5_ and 134.5 µg/m^3^ (SD = 17.20) for PM_10_, which served as average exposure levels in the health impact assessment. *Figure 4* shows the annual proportions of avoidable deaths under different exposure scenarios. Sustained reduction of long-term exposure to the Senegalese guideline values could avoid 6.16% (95% CI: 4.70-6.87) and 30.97% (24.37 - 42.34) of natural-cause mortality for PM_2.5_ and PM_10_, respectively, while reduction to the WHO guideline values could avoid 19.55% (15.18 - 21.62) and 37.42% (29.76 - 50.15). For respiratory mortality, the corresponding avoidable fractions were 7.57% (2.41 - 12.78) for PM_2.5_ and 65.73% (42.34 - 80.68) for PM_10_ under the Senegalese guideline values, and 23.61% (8.01 - 37.36) and 74.19% (50.15 - 87.49) under the WHO guideline values. For circulatory mortality, reducing PM_2.5_ exposure to the Senegalese and WHO guideline values could avoid 8.26% (6.87 - 10.26) and 25.54% (21.61 - 30.95) of deaths, respectively.

**Figure 4:**
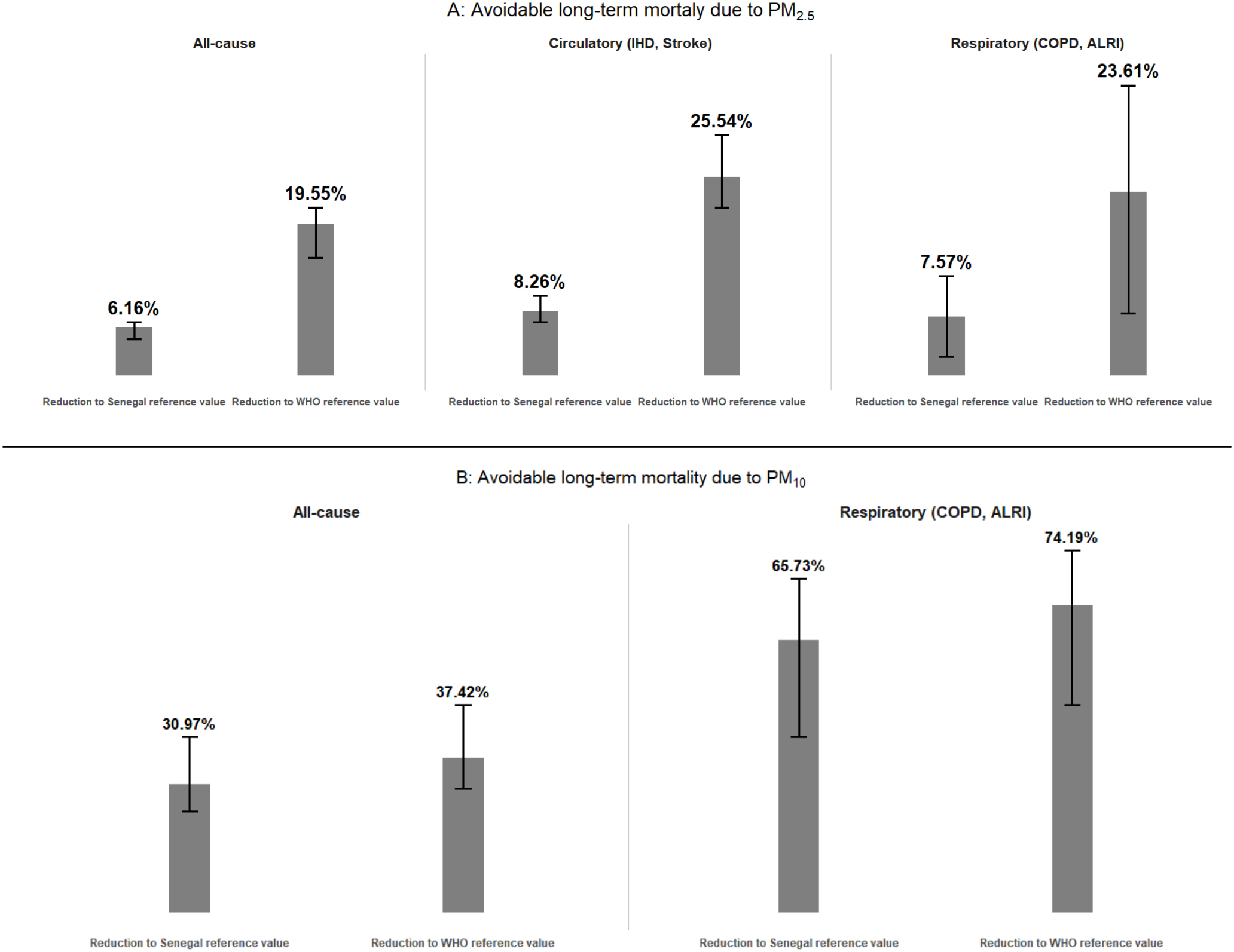
Proportion of long-term mortality that could be avoided by reducing exposure to (A) PM_2.5_ and (B) PM_10_ to the Senegalese and WHO annual guideline values. Error bars represent 95% confidence intervals derived from the confidence limits of the relative risks.

## DISCUSSION

The present study aimed to characterize the temporal evolution of PM_2.5_ and PM_10_ concentrations in Dakar, to forecast their daily mean concentrations using statistical and machine-learning models, to assess local emission influences, and to estimate long-term avoidable mortality.

Our findings reveal that PM_2.5_ and PM_10_ concentrations in Dakar consistently exceed both WHO annual guidelines (5 μg/m^3^ for PM_2.5_ and 15 μg/m^3^ for PM_10_) and Senegalese national thresholds (25 μg/m^3^ and 40 μg/m^3^, respectively), confirming the scale of particulate matter pollution as a major public health concern in Dakar. These observations are consistent with prior studies in sub-Saharan African cities, which have documented PM_2.5_ concentrations far exceeding levels typically reported in European and North American cities [42–44].

Also, a clear seasonal pattern was observed, with peak concentrations occurring during the December–January–February quarter and the lowest levels recorded between July and September. This seasonality is well established in the West African context and is primarily driven by the Harmattan, a northeasterly trade wind that transports large quantities of dust from the Saharan and Sahelian regions toward the coastal areas of West Africa during the dry season (November-March) [45]. During this period, PM_10_ and PM_2.5_ anomalies peak sharply in Senegal, as previously documented in studies showing the highest weekly mean PM_10_ values occurring in December and approximately 3 to 5 times above air quality standards [45]. The rainy season (July-September), associated with the West African Monsoon, contributes to wet deposition and the washout of airborne particles, explaining the observed concentration troughs during these months [46]. These findings reinforce the critical role of the Harmattan season in driving PM exceedances in Dakar and underscore the need for seasonal early warning systems and population protection measures during the dry season.

All three forecasting models SARIMA, PROPHET and XGBoost showed reasonable agreement with the observed data over the 2010-2020 period. However, XGBoost demonstrated clearly superior predictive accuracy, with RMSE and MAE values of 6.4 and 4.4 for PM2.5, and 24.2 and 16.8 for PM10, substantially outperforming both SARIMA and PROPHET. This finding is consistent with the growing body of literature. Unlike linear statistical models such as SARIMA, which rely on assumptions of stationarity and linearity, and Prophet, which is essentially additive, XGBoost is better suited to modeling the complex and nonlinear temporal evolution of air pollution concentrations [47].

Comparison of monitoring stations showed that PM_10_ levels were highest at the urban background station and significantly lower at the industrial and traffic stations, whereas PM_2.5_ levels did not differ between the traffic and industrial stations. This finding is consistent with a source apportionment study that reported similar coarse PM concentrations at HLM and Yoff, described by the authors as an industrial site and a roadside urban site, respectively. That study also found a predominance of crustal and marine elements and a strong influence of desert dust transport. The authors concluded that local emissions were not the dominant factor and that particulate levels in Dakar were mainly driven by mineral particles, originating from both desert dust and locally resuspended dust [48]. This conclusion, combined with the marked seasonality observed in our study with peaks during the Harmattan, indicates that a mineral and marine component, present throughout the city, largely determines PM levels in Dakar. In contrast, a study conducted at a traffic site in central Dakar identified traffic, including resuspended road dust, as the main source of PM_10_ and PM_2.5_, although mineral dust and sea salt together still accounted for about 45% of PM_10_ [42]. These results are not contradictory with ours, as the two studies do not measure the same thing: that study quantified the share of each source in the mass measured at a single site, whereas our analysis compared total PM levels between stations representative of areas of the Dakar region. A site may thus have traffic as its main source without exhibiting higher total levels than a background site receiving larger amounts of dust. Moreover, that study focused on a traffic hotspot near a busy crossroad and market, during a short dry-season campaign. Local emissions are therefore superimposed on a high regional background, without diminishing their health relevance, as particles collected in Dakar have shown marked pro-inflammatory effects [21].

The projected annual mean exposure for 2021–2030 (33.26 µg/m^3^ for PM_2.5_ and 134.5 µg/m^3^ for PM_10_) substantially exceeds both national and WHO guideline values. These levels occur in a regional context where air pollution was responsible for about 1.1 million deaths in Africa in 2019, including 383,000 attributable to ambient PM_2.5_ [49]. Avoidable mortality fractions were markedly higher for PM_10_ than for PM_2.5_, particularly under the Senegalese scenario. This difference reflects the very high concentrations of coarse particles in Dakar: at 134.5 µg/m^3^, PM_10_ levels are more than three times the Senegalese guideline (40 µg/m^3^). Moreover, aligning national standards with WHO guidelines would provide an additional gain of approximately 13.4 and 6.5 percentage points of avoidable natural-cause mortality for PM_2.5_ and PM_10_, respectively. These results are consistent with available evidence from sub-Saharan Africa. In Senegal, a geo-epidemiological study thus estimated a mean PM_2.5_ concentration of 34.7 µg/m^3^ in 2019, close to our estimate. Using GBD exposure–response functions, that study also obtained high attributable mortality fractions: 29% for ischemic heart disease, 45% for stroke, 35% for COPD and 25% for lower respiratory infections [50]. Similarly, in Nairobi, PM_2.5_ exposure of 18.4 µg/m^3^ was associated with 6.9 - 9.7% of adult non-accidental deaths above the WHO guideline [51]. By comparison, the higher fraction obtained for PM_2.5_ in Dakar (19.6%) is consistent with an exposure nearly twice as high. For PM_10_, however, comparable health impact assessments remain scarce in sub-Saharan Africa. Modelling studies nevertheless show that natural aerosols are the main contributor to PM_10_ mass in the Sahel, including in Senegal. They further attribute 42% of air pollution-related premature deaths in West Africa to natural sources, dominated by desert dust [52], which is consistent with the predominance of the mineral component observed in Dakar. To reduce exposure, experience in other settings shows that air quality regulation, low-emission zones and cleaner transport can substantially reduce PM_2.5_ levels and their associated health risks [24]. In Dakar, controlling dust resuspension and local combustion sources could, in the same way, reduce population exposure over time.

This study has several strengths. To our knowledge, it is the first in Dakar to combine such a long historical record of PM_2.5_ and PM_10_ monitoring data, comparative time-series forecasting and health impact assessment. The comparison of three modelling approaches allowed the selection of the most accurate exposure model, and relative risks were taken from the meta-analysis commissioned by the WHO for its 2021 air quality guidelines [41]. The proposed framework relies on routinely collected data and could be replicated in other sub-Saharan African cities with limited monitoring capacity.

This study also has limitations. First, the relative risks were derived mainly from cohorts conducted in high-income countries at much lower exposure levels [41]. They may not reflect exposure–response relationships in sub-Saharan African populations, and their log-linear extrapolation to concentrations as high as 134.5 µg/m^3^ for PM_10_ likely overestimates the avoidable fractions, particularly for PM_10_. They also assume that all particles are equally toxic, whereas the toxicity of mineral dust, which dominates PM_10_ in Dakar, remains uncertain [52]. In addition, the computed fractions assume a causal relationship and a sustained reduction in exposure. Since a substantial part of PM_10_ in Dakar originates from Saharan dust, which cannot be controlled locally, the WHO scenario for PM_10_ should be regarded as theoretical rather than achievable. Second, exposure was derived from a single aggregated time series, which ignores spatial heterogeneity within Dakar, and the monitoring network had substantial missing data (up to 44.4%); despite SARIMA-based imputation, residual uncertainty remains. Third, the contribution of emission sources was inferred from contrasts between station types, each represented by a single site, rather than from chemical speciation, and the regional background station could not be included in the analysis. These contrasts indicate the relative importance of predominant local influences but do not provide a quantitative source apportionment. Finally, morbidity outcomes were not assessed, and the health impact assessment relied on exposure forecasts that assumed stable emission patterns. Future studies combining chemical speciation, an increment approach relative to a background station, and emission scenario modelling would strengthen these estimates

## CONCLUSION

Between 2010 and 2020, PM_2.5_ and PM_10_ concentrations in Dakar persistently exceeded national and WHO guideline values, with seasonal peaks during the Harmattan. Moreover, PM_10_ levels were highest at the urban background station, suggesting that a regional, mainly mineral component dominates particulate pollution throughout the city, on which local emissions are superimposed. Among the models compared, XGBoost provided the most accurate forecasts. Based on projected exposure, sustained reduction to WHO guideline values could avoid 19.6% of natural-cause mortality for PM_2.5_ and up to 37% for PM_10_, although PM_10_ estimates should be interpreted with caution. Particulate pollution thus represents a substantial public health burden in Dakar, part of which can be reduced through local action. Such action involves controlling dust resuspension and local combustion sources, particularly traffic. It should be complemented during the Harmattan season by protective measures such as early warning systems and advice to vulnerable groups, together with strengthened monitoring and the alignment of national standards with WHO recommendations.

## Data Availability

Data used in this study were provided by the Air Quality Management Centre of Senegal and are not publicly available. Data may be obtained from the CGQA upon reasonable request and with its permission. The code used for the analyses is available from the corresponding author upon reasonable request.

## LIST OF ABBREVIATIONS

AF: Attributable Fraction
ALRI: Acute Lower Respiratory Infection
AQG: Air Quality Guideline
CGQA: Centre de Gestion de la Qualité de l’Air Quality
COPD: Chronic Obstructive Pulmonary Disease
IHD: Ischemic Heart Disease
MAE: Mean Absolute Error
PM_2.5_: Particulate Matter ≤2.5 μm
PM_10_: Particulate Matter ≤10 μm
RMSE: Root Mean Square Error
RR: Relative Risk
SARIMA: Seasonal Autoregressive Integrated Moving Average
WHO: World Health Organization
XGBoost: Extreme Gradient Boosting.

## DECLARATIONS

### Ethics approval and consent to participate

Not applicable

### Consent for publication

Not applicable

### Availability of data and materials

Not applicable

### Authors’ contributions

Conceptualization: Mouhamadou Lamine Daffe, Jay Grenfield, Sophie Dabo-Niang; Funding acquisition: Agnes Kiragga, Moussa Sarr; Project administration: Miranda Barasa, Anicet Onana Akoa, Bertrand Hugo Mbatchou, Agnes Kiragga, Moussa Sarr; Supervision: Jay Grenfield, Sophie Dabo-Niang; Methodology: Mouhamadou Lamine Daffe, Jay Grenfield, Sophie Dabo-Niang; Resources and validation: André Dioh, Aminata Mbow-Diokhane; Data curation and formal analysis: Mouhamadou Lamine Daffe, Ousmane Diouf, Letisha Najjemba, Dorothy Mailosi; Writing – original draft: Mouhamadou Lamine Daffe, Ousmane Diouf; Writing – review & editing: Letisha Najjemba, Dorothy Mailosi, Ngu Winston Asanga, Fankoua Tchaptchet Luc Baudoin, Suzan Nakasendwa, Christine Ger, Fatoumata Bah, André Dioh, Aminata Mbow-Diokhane, Anicet Onana Akoa, Miranda Barasa, Bertrand Hugo Mbatchou, Jay Grenfield, Sophie Dabo-Niang, Agnes Kiragga, Moussa Sarr.

## Acknowledgement

We would like to sincerely thank everyone who made this study possible. Our deepest appreciation goes to our mentors from the African Population and Health Research Center (APHRC), IRESSEF - Institute for Health Research, Epidemiological Surveillance, and Training, and the Data Science Without Borders (DSWB) consortium, for their guidance, insights, and encouragement throughout the research process; their support was invaluable in shaping both the focus and quality of this work. We are grateful to the teams in charge of Dakar’s air quality monitoring Center (CGQA) for providing access to the data, as well as the workers participating in data collection, cleaning, and validation, whose efforts serve as the foundation for our study. Finally, we would like to thank our colleagues, scholars and collaborators for their constructive talks, shared ideas, and technical assistance, which enhanced the analysis and strengthened our interpretations.

## Declaration of generative AI and AI-assisted technologies in the writing process

During the preparation of this manuscript, the authors used Claude (Anthropic) and ChatGPT (OpenAI) to assist with language editing, structural refinement, and revision of the Discussion. The authors reviewed and approved all AI-assisted content and remain fully responsible for the final manuscript.

